# Graded Insulin Suppression Test (GIST) to Detect Primary Hyperinsulinemia: A Pilot & Feasibility Study

**DOI:** 10.64898/2026.12.23.26371355

**Authors:** Luca Sacchetta, Ishwari Nagnur, Ekaterina von Rauchhaupt, Nur Bedeir, Zachary D. Sone, Blandine Laferrère, Domenico Tricò, Joshua R. Cook

## Abstract

Fasting hyperinsulinemia in obesity is usually interpreted as compensation for (secondary to) insulin resistance. In some people, however, hyperinsulinemia may be primary – that is, exceeding the concentration required to maintain euglycemia. Although characterizing human hyperinsulinemia as primary vs. secondary has important prognostic and therapeutic implications, there is no established method to do so. To this end, we designed the Graded Insulin Suppression Test (GIST), a pancreatic clamp-based method comprising two parts. First, we measure insulin “need” as the glycemic response to the 180-minute Hyperinsulinemia Normalization Test (HINT), in which we infuse insulin at 2 mU/m^2^/min to achieve steady-state insulin <10 µU/mL in all participants, plus basal glucagon replacement. Second, we measure insulin sensitivity using the 120-minute glucagon-modified Insulin Suppression Test (IST) in which we co-infuse insulin at 32 mU/m^2^/min and dextrose (267 mg/m^2^/min). We performed the GIST in 10 lean (Ln) participants and 10 participants with obesity (Ob), all with normal fasting glucose and hemoglobin A_1c_. We achieved HINT steady-state serum insulin <10 µU/mL in 18 of 20 participants, and plasma glucose reached steady state in both phases. Of the three Ob participants with fasting hyperinsulinemia and valid HINTs, two had insulin-normalized glucose levels below the range predicted from participants with normal fasting insulin, consistent with primary hyperinsulinemia. During IST, one had normal insulin sensitivity, suggesting pure primary hyperinsulinemia, and the other had insulin resistance, suggesting “carryover” primary hyperinsulinemia. We conclude that the GIST is feasible and may identify individuals whose fasting insulin level exceeds their glycemic insulin “need.”

## Introduction

Fasting hyperinsulinemia is a common feature of obesity and has traditionally been interpreted as a compensatory response of the pancreatic β cell to maintain euglycemia in the face of insulin resistance^1^. Alternatively, hyperinsulinemia may also arise as a *primary* defect, independent of insulin resistance and glycemic requirements. Such *primary hyperinsulinemia* may then go on to promote insulin resistance, weight gain and numerous other hyperinsulinemic comorbidities^2–6^. This concept of primary hyperinsulinemia hinges upon the dissociability of insulin “need” from insulin sensitivity – that is, high insulin levels in people with primary hyperinsulinemia are at least partly redundant from a glycemic standpoint. Yet, unlike insulin-producing tumors or congenital hyperinsulinism, such low-grade primary hyperinsulinemia does not cause overt hypoglycemia because it is presumably counterbalanced by an intact counterregulatory response and negative β-cell feedback by falling glucose.

Several observations in humans are consistent with the primary hyperinsulinemia hypothesis. In people with obesity, insulin secretion is increased independently of insulin sensitivity^7^, and fasting hyperinsulinemia can precede the development of insulin resistance and itself contribute to the slide toward type 2 diabetes^8–13^. In addition to indirectly contributing to insulin resistance by fueling weight gain^3^, hyperinsulinemia directly impairs insulin action in both experimental^14^ and clinical^15^ settings. Although pharmacologic inhibition of insulin secretion can promote weight loss in people with obesity without impairing glucose tolerance^16,17^, the benign glycemic impact of insulin-lowering therapy is apparent even before weight loss occurs^18^. The absence of an iatrogenic deterioration in glucose metabolism with direct insulin lowering evidently reflects either counterbalancing by acute insulin resensitization^4,15,19^ or unmasking glycemic redundancy (*i.e.*, “primariness”) of baseline hyperinsulinemia.

Most of this evidence derives from observational studies, in which the contribution of insulin excess is difficult to separate from that of insulin resistance^5,6^. We believe that reliably identifying primary hyperinsulinemia is medically important because it would allow rational candidate selection for clinical trials of “insulin-lowering therapy” in hyperinsulinemia-associated disease states, including metabolic dysfunction-associated steatotic liver disease^20–22^, polyendocrine metabolic ovarian syndrome^23^, or even prevention of type 2 diabetes itself ^4^. Yet, to our knowledge, no metabolic test has been developed to determine whether elevated fasting insulin exceeds the amount required to maintain fasting glycemia in a given person. We reasoned that evaluating the glycemic necessity of an individual’s hyperinsulinemia requires a “knockdown” approach: observing the glucose response to acute normalization of fasting insulin. Those with secondary hyperinsulinemia would be expected to exhibit a clear rise in glucose due to suppression of compensatory hyperinsulinemia, while those with primary hyperinsulinemia would be expected to better tolerate enforced euinsulinemia.

Based on this reasoning, we designed the Graded Insulin Suppression Test (GIST), a two-step, pancreatic clamp-based method to characterize individuals’ hyperinsulinemia – that is, the extent to which it is primary *vs.* secondary – by simultaneously quantifying both insulin “need” and insulin sensitivity. The novel aspect of the GIST is its first step, which we call the Hyperinsulinemia Normalization Test (HINT), that assesses insulin “need” as the glycemic response to acute normalization of high insulin levels. In this pilot and feasibility study, we evaluated whether the GIST can normalize fasting circulating insulin and achieve stable glycemic steady states in lean participants and in participants with obesity. In both body mass index-based groups, we studied only individuals without prediabetes or diabetes, as these conditions are, by definition, incompatible with primary hyperinsulinemia. Our goal was to identify individuals with obesity whose fasting hyperinsulinemia may not be explained by insulin resistance alone.

## Methods

### Participants

We conducted a non-randomized cross-sectional GIST pilot and feasibility study at Columbia University Irving Medical Center (CUIMC) between September 2024 and October 2026. Inclusion criteria were age 18-65 years; body mass index (BMI) 18-25 kg/m^2^ for the Lean (Ln) group or 30-45 kg/m^2^ for the Obesity (Ob) group; and fasting serum insulin ≥4 µU/mL. Major exclusion criteria were: history of diabetes or prediabetes; screening fasting plasma glucose ≥100 mg/dL and/or glycated hemoglobin (HbA_1c_) ≥5.7%; body weight change ≥5% within 6 months; previous bariatric surgery or use of weight-loss medications within 3 months; significant cardiovascular, lung, kidney, or liver disease; and pregnancy or lactation. All participants gave written informed consent prior to enrollment. The study was conducted according to Good Clinical Practice, approved by the CUIMC Institutional Review Board, and pre-registered on ClinicalTrials.gov (NCT06592261).

### Experimental design

We adapted the pancreatic clamp technique into the Graded Insulin Suppression Test (GIST), which consists of two phases: a 180-min euinsulinemic Hyperinsulinemia Normalization Test (HINT) followed by a 120-minute hyperinsulinemic glucagon-modified Insulin Suppression Test (IST)^24–28^ (Figure 1A). The HINT measures insulin “need”: the extent to which plasma glucose rises in response to hyperinsulinemia normalization. The IST measures insulin resistance^24,25^, providing metabolic context for the HINT.

**Figure 1.**
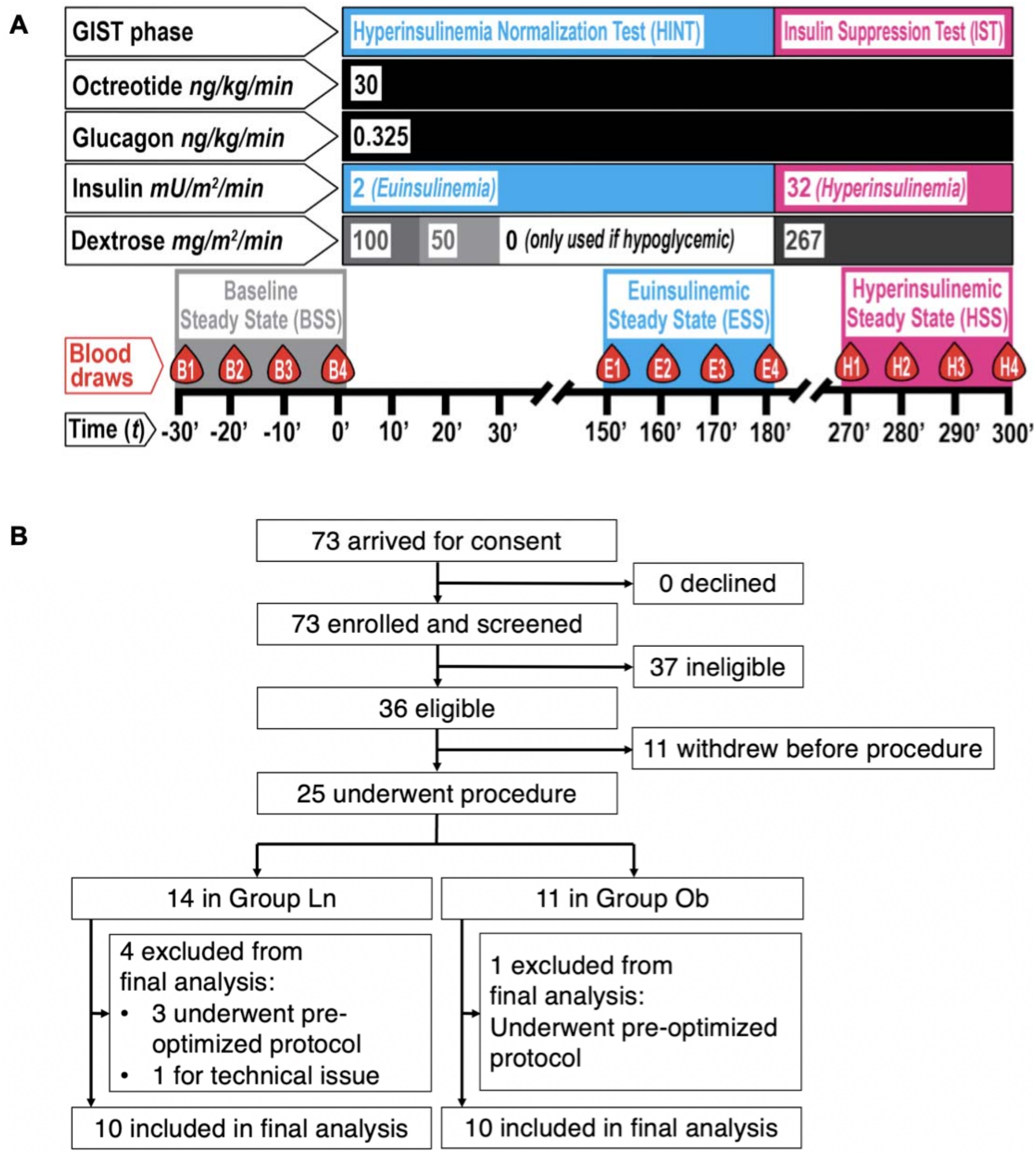
**A.** GIST study design. **B.** Census diagram illustrating the flow of participants through the enrollment process. *Abbreviations:* GIST, Graded Insulin Suppression Test

Participants were admitted to the CUIMC inpatient clinical research unit around 08:00 after an overnight fast of about 12 hours; they were asked to avoid intense physical activity and alcohol for 48 hours prior. Intravenous infusion of regular human insulin (Humulin-R^®^, Eli Lilly & Co., Indianapolis, IN, USA), dextrose 20% (ICU Medical, Inc., San Clemente, CA, USA), and octreotide (30 ng/kg/min; Avet Pharmaceuticals, East Brunswick, NJ, USA)^29,30^ mixed with glucagon (0.325 ng/kg/min; Fresenius USA, Waltham, MA, USA)^31,32^ were infused using Harvard Apparatus PHD ULTRA syringe pumps (Holliston, MA, USA) starting at around 09:00 (*t* = 0 min). Insulin and octreotide + glucagon were prepared in normal saline (0.9%) containing albumin 0.4% [w/v] (Albuked^TM^, Kedrion Biopharma, Fort Lee, NJ, USA). During the HINT (euinsulinemic) phase, insulin was infused at 2 mU/m^2^/min to mimic euinsulinemia. Dextrose 20% was infused at 100 mg/m^2^/min (*t* = 0-15 min) and 50 mg/m^2^/min (*t* = 15-30 min) to prevent early octreotide-induced hypoglycemia^33,34^ but was held from *t* = 30-180 min. During the IST (hyperinsulinemic) phase (*t* = 180-300 min), the insulin infusion rate was raised to 32 mU/m^2^/min and dextrose 20% was infused at 267 mg/m^2^/min ^25^; octreotide and glucagon continued at the same rates. Steady-state glucose and insulin at baseline (BSS, *t* = -30 to 0 min), euinsulinemia (ESS, *t* = 150-180 min), and hyperinsulinemia (HSS, *t* = 270-300 min) were calculated as the mean of four values measured at 10-minute intervals. Four Ob participants underwent the GIST twice under the same protocol.

### Biochemical analyses

Plasma glucose concentrations were measured at bedside using YSI 2500 glucose oxidase analyzers (Yellow Springs Instruments, Yellow Springs, OH, USA) for real-time monitoring. Reported steady-state glucose levels were measured by the CUIMC clinical core laboratory on fluoridated plasma samples. Serum insulin and C-peptide were measured by quantitative chemiluminescent immunoassay by Associated Research and University Pathologists (ARUP, Salt Lake City, UT, USA). The CUIMC Irving Institute for Clinical and Translational Research Biomarkers Core Laboratory measured free fatty acids (FFA) by colorimetric assay (Wako NEFA HR-2, Fujifilm, Tokyo, Japan) and glucagon by ELISA (Mercodia, Uppsala, Sweden).

### Statistical analysis

Continuous variables are presented as mean ± standard deviation (SD). Categorical variables are presented as counts. Differences across groups were tested with the Wilcoxon rank-sum test or Fisher exact test. Correlations were assessed with Spearman’s rank correlation coefficient. Within-group changes were assessed by paired *t* test. Steady state was defined by a coefficient of variation below 5% of the four plasma glucose values measured during each steady-state period. Changes in glucose, insulin and C-peptide over the phases of the protocol were assessed with repeated-measures ANOVA, testing the effects of group (G), time (T) and their interaction (G×T). Reproducibility of ESS glucose was expressed as the within-participant coefficient of variation (CV), calculated as the standard deviation of the two measurements divided by their mean and averaged across participants. Two-sided *p* values <0.05 were considered statistically significant. Descriptive statistics and group comparisons were performed with JMP Pro 19.0.3 (SAS Institute Inc., Cary, NC, USA). Linear models were fitted with Python 3.13 (pandas 3.0.5, NumPy 2.5.3, SciPy 1.18.1 and statsmodels 0.15.0). Figures were produced with GraphPad Prism 8.4.3 (GraphPad Software, San Diego, CA, USA). Four single insulin values (all from HSS: 1 in Group Ln, 3 in Group Ob) were excluded from the descriptive and comparative statistics because hemolysis rendered the results of those individual (*i.e.*, 1 of 4) steady-state time points uninterpretable. For these 4 participants, Hyperinsulinemic Steady State insulin (HSS-I) was calculated as the mean of the remaining 3 steady-state values. However, the hemolyzed values were included in the calculation of repeated-measures ANOVA.

We explored primary hyperinsulinemia at the individual level. Fasting hyperinsulinemia was defined as BSS insulin (BSS-I) above the highest value observed in reference cohort (Ln). The HINT was considered valid when ESS insulin (ESS-I) normalized into the BSS-I range observed in Ln. In the first step of the analysis, the glucose response to insulin normalization was assessed with an ordinary least squares model of ESS glucose (ESS-G) as a function of ESS-I and BSS glucose (BSS-G), fitted in all participants with BSS-I within the Ln range. For each participant, the ESS-G residual (*observed − predicted ESS-G*) was calculated, and the range of residuals in the reference participants was taken as the normal limits. An ESS-G residual below the lower limit was considered suggestive of primary hyperinsulinemia, while a residual within the limits was considered consistent with secondary hyperinsulinemia (*i.e.*, required to maintain fasting glycemia). In the second step of the analysis, insulin resistance during HSS was assessed as ln(HSS-G × HSS-I) (insulin resistance index) to capture a lower glucose disposal per unit of circulating insulin. This insulin resistance index was modeled as a function of BSS-G by ordinary least squares in Ln. Participants who developed hypoglycemia during HSS were excluded from this reference model but were retained in all other analyses. Residuals were then standardized by ***s***√(**1** – ***h***) in participants contributing to the model and by ***s***√(**1** + ***h***) in all others, where *s* is the root mean square error and *h* the leverage. Among participants with an ESS-G residual below the lower limit, a standardized insulin resistance index residual ≤2 suggested constitutive primary hyperinsulinemia and >2 suggested carryover primary hyperinsulinemia.

## Results

### Study participants

Participant flow is summarized in Figure 1B; 10 participants in the Ln group and 10 in the Ob group completed the study and were included in final analysis. Participants’ characteristics at screening are reported in Table 1.

**Table 1.** Characteristics of participants at screening. Data are mean ± SD or counts from the screening visit. *p* values are from the Wilcoxon rank-sum test or, for sex, Fisher’s exact test. HOMA-IR was calculated as fasting glucose (mg/dL) × fasting insulin (µU/mL) ÷ 405. *Abbreviations:* BMI, body mass index; HOMA-IR, Homeostasis Model Assessment of Insulin Resistance; Ln, lean; Ob, obesity.

| **Parameter** | **Overall** (*n* = 20) | **Group Ln** (*n* = 10) | **Group Ob** (*n* = 10) | *p* value |
|---|---|---|---|---|
| Age, years | 33 ± 12 | 36 ± 15 | 31 ± 7 | 0.849 |
| Sex (M:F), n | 10:10 | 5:5 | 5:5 | 1.000 |
| Weight, kg | 82.2 ± 21.0 | 64.2 ± 7.5 | 100.2 ± 13.4 | **<0.001** |
| BMI, kg/m<sup>2</sup> | 27.9 ± 6.4 | 21.9 ± 2.0 | 33.8 ± 2.2 | **<0.001** |
| Hemoglobin A<sub>1c</sub>, % | 5.2 ± 0.3 | 5.2 ± 0.3 | 5.1 ± 0.2 | 0.712 |
| Fasting glucose, mg/dL | 87 ± 6 | 86 ± 7 | 88 ± 5 | 0.363 |
| Fasting insulin, µU/mL | 11 ± 8 | 6 ± 1 | 16 ± 9 | **0.005** |
| HOMA-IR | 2.4 ± 1.9 | 1.2 ± 0.3 | 3.7 ± 2.0 | **0.007** |

### Hyperinsulinemia normalization and glucose responses

Octreotide suppressed insulin secretion from baseline to ESS in all participants, as indicated by the fall in C-peptide (−66.9 ± 10.8%; Figures 2A-B). Suppression was greater in Ln than in Ob (ΔC-peptide -71.8 ± 7.8% *vs* - 62.0 ± 11.5%, *p* = 0.037). Over the same interval, mean serum insulin declined from 5 ± 2 µU/mL at BSS to 4 ± 1 µU/mL at ESS in Ln (*p* = 0.011); mean serum insulin fell from 15 ± 9 at BSS to 8 ± 4 µU/mL at ESS in Ob (−43 ± 25%; *p* = 0.003), a larger decrease than in Ln (G×T *p* = 0.007; Figures 2C-D). The HINT normalized insulin at ESS; ESS-I fell within the goal range of <10 µU/mL in 18 of 20 participants. The two participants who did not reach ESS-I <10 µU/mL, both in the Ob group, were considered partial HINT responders. The magnitude of the relative decrease in insulin was positively associated with fasting insulin (Spearman ρ = 0.775, *p* <0.001). During HSS, insulin increased to 77 ± 29 µU/mL in Ob and 51 ± 9 µU/mL in Ln (*p* = 0.004; Figures 2C-D). Plasma glucagon decreased from BSS (6.6 ± 3.9 in Ln and 9.0 ± 4.5 pmol/L in Ob) to ESS (3.3 ± 1.5 and 4.2 ± 1.8 pmol/L, respectively) and HSS (3.3 ± 1.4 and 2.8 ± 1.5 pmol/L, respectively) in both groups, without differences between groups at any steady state (T *p* <0.001, G *p* = 0.549, G×T *p* = 0.186).

**Figure 2.**
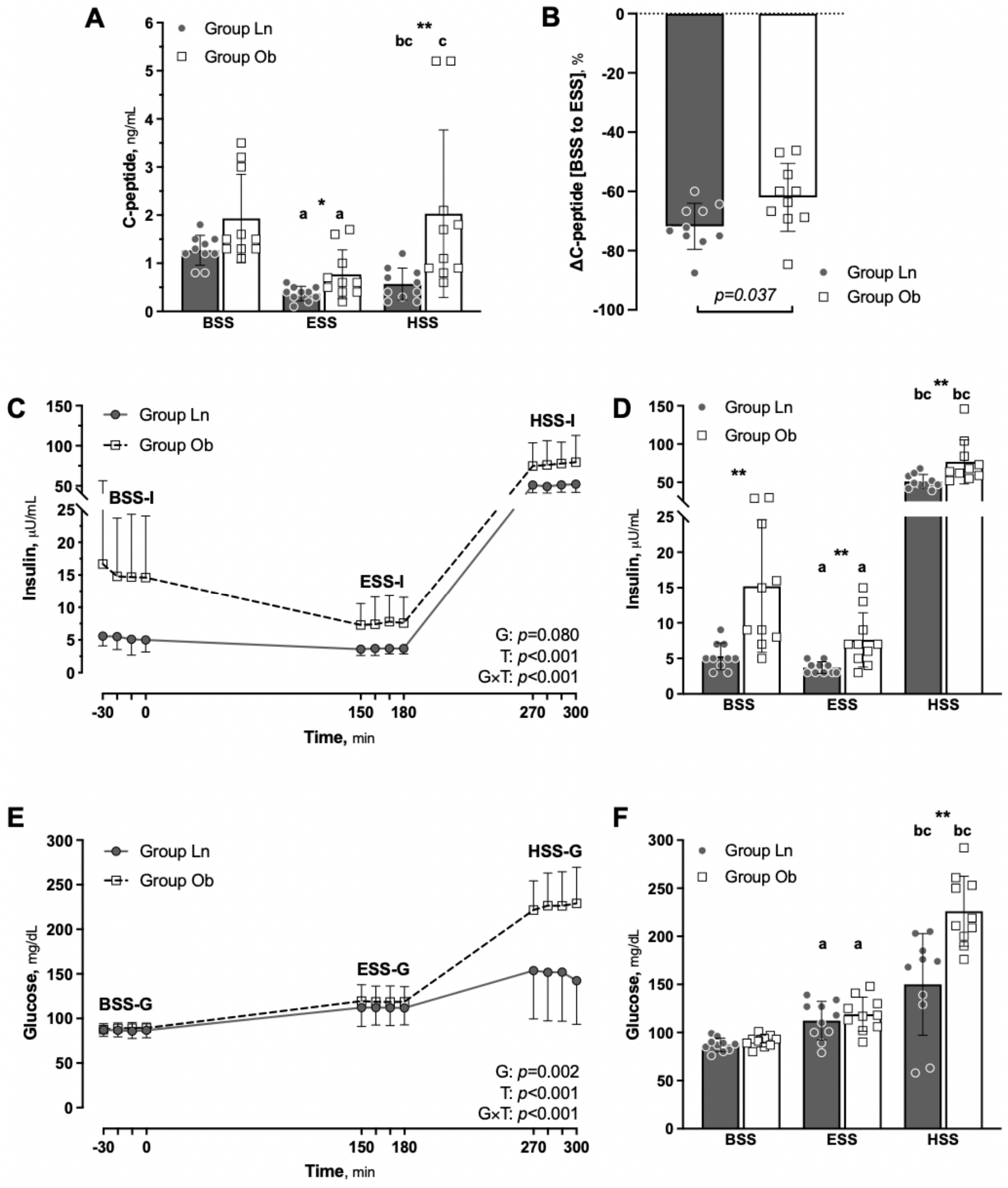
Glucoregulatory response to the Graded Insulin Suppression Test in Group Ln (lean) and Group Ob (obesity) participants. **A.** Plasma C-peptide concentrations at baseline (BSS), euinsulinemic (ESS) and hyperinsulinemic (HSS) steady states: bars show group means and symbols show individual participants. **B.** Percentage variation in C-peptide concentrations from BSS to ESS between groups. **C.** Serum insulin and **E.** plasma glucose sampled at 10-min intervals during the BSS period (*t* = -30 to 0 min), ESS (*t* = 150-180 min) and HSS (*t* = 270-300 min). **D, F.** Insulin and glucose concentrations at BSS, ESS, and HSS: bars show group means and symbols show individual participants. Symbols: Group Ln, shaded circles; Group Ob, open squares. Data presented as mean ± SD. In **C** and **E**: G, T and G×T indicate the *p* values for the effects of group, time and group-by-time interaction from two-way repeated-measures ANOVA. In **A**, **D** and **F**, symbols above the bars denote two families of comparisons. Asterisks, on the upper line, denote between-group comparisons at the same steady state (Wilcoxon rank-sum): * *p* < 0.05, ** *p* < 0.01. Letters, on the lower line above each group’s own bar, denote within-group comparisons between steady states (Wilcoxon signed-rank, *p* < 0.05): a, ESS vs BSS; b, HSS vs BSS; c, HSS vs ESS. Within-group comparisons involving HSS in the Ln group include the 8 participants who completed the IST.

At both ESS and HSS, glucose reached steady state (ESS-G coefficient of variation [CV]: 1.6 ± 0.9% in Ln and 1.8 ± 1.3% in Ob; HSS CV: 4.4 ± 1.6% in Ln and 3.1 ± 1.1% in Ob). After insulin normalization, plasma glucose increased from baseline to ESS by 26 ± 17 mg/dL in Ln and 30 ± 19 mg/dL in Ob, with no difference between groups (G×T *p* = 0.571, Figures 2E-F). The HINT was reproducible; four participants underwent the procedure twice, and their ESS-G differed between tests by 12 mg/dL on average, for a within-participant CV of 7.5%. From baseline to HSS, plasma glucose increased by 87 ± 29 mg/dL in the eight Ln participants who completed the IST portion and by 137 ± 34 mg/dL in Ob participants (G×T *p* = 0.004, Figures 2E-F). Two of the ten Ln participants developed mild, asymptomatic hypoglycemia during HSS (glucose nadirs 58 and 63 mg/dL), which required early GIST termination per protocol. These participants were excluded from the reference model of the insulin resistance index.

Plasma free fatty acids (FFA) did not change from BSS to ESS in either Ln (0.63 ± 0.22 to 0.62 ± 0.23 mmol/L, *p* = 0.851) or Ob (0.47 ± 0.23 to 0.59 ± 0.12 mmol/L, *p* = 0.128) and were suppressed at HSS in both groups (0.08 ± 0.03 mmol/L in each; G×T *p* = 0.273) (Figure 3 A-B). When participants were grouped by fasting insulin, BSS-FFA were lower in the five hyperinsulinemic participants (BSS-I ≥10 µU/mL) than in the euinsulinemic participants (BSS-I <10 µU/mL): 0.32 ± 0.04 *vs* 0.63 ± 0.22 mmol/L, respectively (*p* = 0.015). After completing the HINT, FFA increased in participants with fasting hyperinsulinemia (+0.25 ± 0.14 mmol/L, *p* = 0.015) but not in those with BSS-I <10 µU/mL (−0.01 ± 0.19 mmol/L, *p* = 0.814; G×T *p* = 0.009) (Figure 3 C-D).

**Figure 3.**
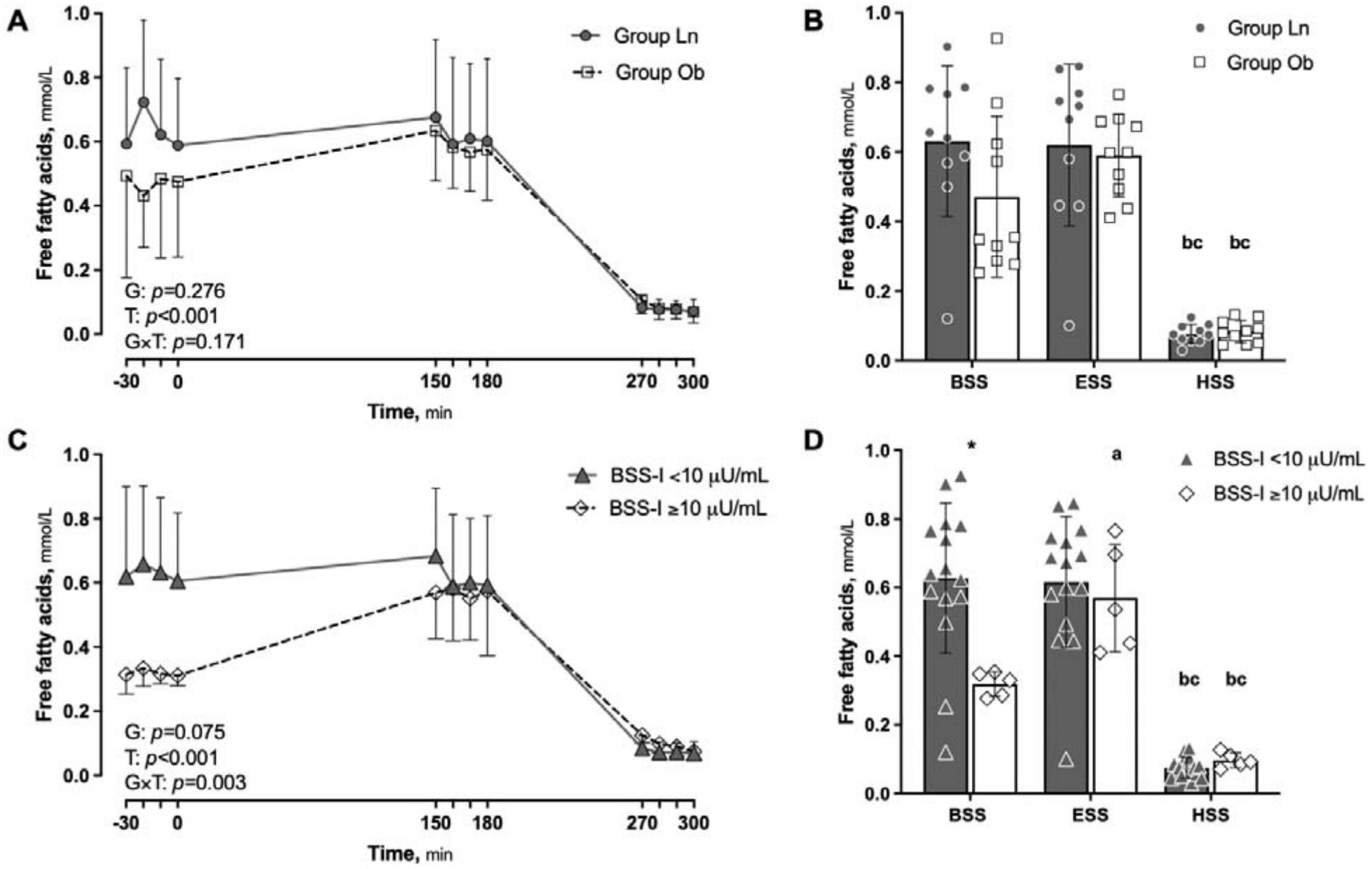
Plasma free fatty acids (FFA) during the graded insulin suppression test (GIST). **A, B.** FFA in Group Ln (*n* = 10) and Group Ob (*n* = 10) participants. **C, D.** FFA in participants with normal fasting insulin (BSS-I <10 µU/mL, *n* = 15; 10 Ln and 5 Ob) and with fasting hyperinsulinemia (BSS-I ≥10 µU/mL, *n* = 5, all from Group Ob). **A, C.** FFA sampled at 10-min intervals during the basal period (BSS, *t* = -30 to 0 min), euinsulinemic steady state (ESS, *t* = 150-180 min) and hyperinsulinemic steady state (HSS, *t* = 270-300 min). **B, D.** FFA at BSS, ESS, and HSS, calculated as the mean of four samples; bars show group means and symbols show individual participants. Symbols: Group Ln, shaded circles; Group Ob, open squares; participants with BSS-I < 10 µU/mL (in Groups Ln and Ob), shaded triangles; participants with BSS-I ≥10 µU/mL (all in Group Ob), open diamonds. Data are mean ± SD. In **A** and **C**, G, T and G×T indicate the *p* values for the effects of group, time and group-by-time interaction from two-way repeated-measures ANOVA on steady-state values. In **B** and **D**, symbols above the bars denote two families of comparisons. Asterisks, on the upper line, denote between-group comparisons at the same steady state (Wilcoxon rank-sum): * *p* < 0.05. Letters, on the lower line above each group’s own bar, denote within-group comparisons between steady states (paired t test, *p* < 0.05): a, ESS vs BSS; b, HSS vs BSS; c, HSS vs ESS.

### Identification of primary hyperinsulinemia

Five of the ten participants in Group Ob had fasting hyperinsulinemia (*i.e.*, serum insulin levels above the Ln control range, BSS-I ≥10 µU/mL); the other five had BSS-I within the Ln range and were included, together with the Ln participants, in the reference model of insulin need. Two of the five participants with fasting hyperinsulinemia did not reach ESS-I <10 µU/mL (ESS-I values: 13 and 15 µU/mL), and their HINTs were considered uninterpretable. In the reference participants, ESS-G residuals ranged from -32 to +24 mg/dL. Of the three participants with fasting hyperinsulinemia and valid HINTs, two had ESS-G residuals below the lower limit (−38 and -39 mg/dL), consistent with primary hyperinsulinemia (Figure 4A). One of the two subjects with evidence of primary hyperinsulinemia displayed standardized residuals of the insulin resistance index within the Ln reference range and was classified as pure primary hyperinsulinemia. The other subject was classified as “carryover” primary hyperinsulinemia – that is, primary hyperinsulinemia in the fasting HINT but secondary hyperinsulinemia in the postprandial-like IST, in which they displayed marked insulin resistance (Figure 4B). The participant with evidence of pure primary hyperinsulinemia had BSS-I 15 µU/mL that decreased to 7 µU/mL at ESS and a glucose increase of 14 mg/dL from BSS to ESS. This participant showed the smallest increase of FFA during the HINT (+0.08 mmol/L).

**Figure 4.**
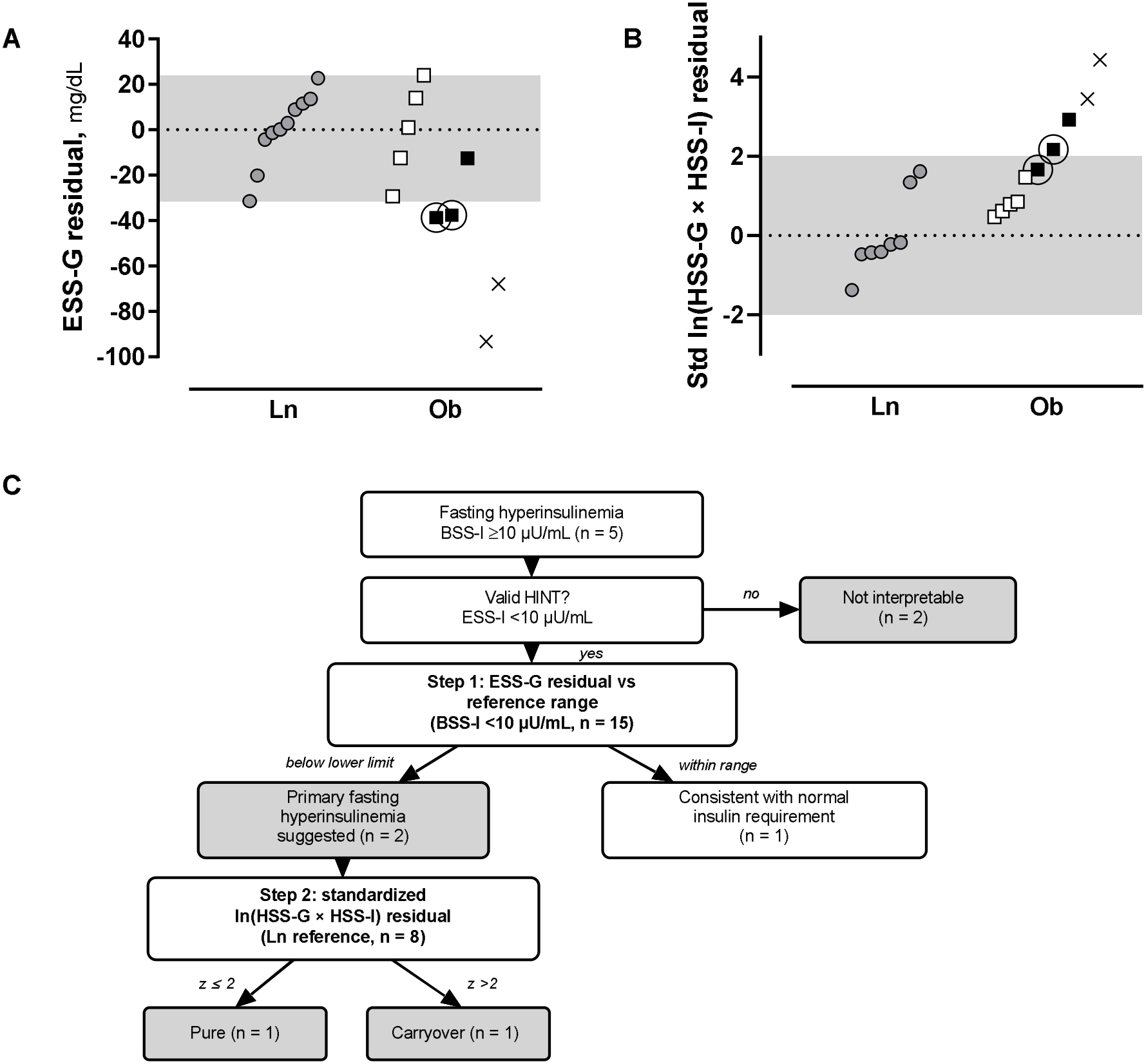
Two-step interpretation of the HINT/GIST in participants with obesity and fasting hyperinsulinemia. **A.** ESS-G residual (observed minus predicted ESS-G) from a linear model of ESS-G on ESS-I and BSS-G fitted in all participants with BSS-I <10 µU/mL (*n* = 15: 10 Ln and 5 Ob). The shaded area indicates the range of residuals in the reference participants (−31.5 to +23.8 mg/dL), taken as the normal limits. **B.** Standardized residual of ln(HSS-G × HSS-I) from a linear model on BSS-G fitted in the 8 Ln participants who completed the hyperinsulinemic step (IST); the two Ln participants in whom the test was interrupted for hypoglycemia were excluded and are not shown. The dashed line indicates the classification threshold (*z* = 2). **C.** Interpretive flowchart. Ln, shaded circles; Ob with BSS-I <10 µU/mL, open squares; Ob with BSS-I ≥10 µU/mL, black squares; Ob partial responders (ESS-I ≥10 µU/mL, test not interpretable), crosses. Circles indicate the two Ob participants with fasting hyperinsulinemia and an ESS-G residual below the lower normal limit. BSS, basal steady state; ESS, euinsulinemic steady state; HSS, hyperinsulinemic steady state; -G, plasma glucose; -I, serum insulin; HINT, Hyperinsulinemia Normalization Test; Ln, lean; Ob, obesity.

## Discussion

In this pilot and feasibility study, the GIST reduced circulating insulin to concentrations <10 µU/mL in 18 of 20 participants and produced stable glucose concentrations at both ESS and HSS. During the HINT, plasma glucose increased to a similar extent in Ln and Ob participants, although the mean reduction in insulin was larger in Ob. At the individual level, two of the three Ob participants with both fasting hyperinsulinemia and a valid HINT had ESS glucose concentrations that were lower than predicted from participants with baseline fasting euinsulinemia. This novel metabolic test therefore has yielded, to our knowledge, the first direct evidence of euglycemic primary hyperinsulinemia in humans. Furthermore, although assessed in only four participants, the within-participant variability of ESS-G was at least as good as that reported for insulin-stimulated glucose disposal during the hyperinsulinemic-euglycemic clamp^35^ and for steady-state plasma glucose during the standard IST^36^, suggesting excellent reproducibility of the method.

If fasting insulin were entirely required to maintain euglycemia, its reduction should increase plasma glucose, and a larger reduction of insulin should produce a larger rise in glucose. The observation that some participants tolerated considerable insulin lowering without a greater increase in glucose suggests that some proportion of the fasting hyperinsulinemia of obesity exceeds the requirement to maintain euglycemia. This interpretation aligns with studies showing increased fasting insulin secretion in obesity independently of insulin sensitivity^7,9,37^ and a higher prevalence of hyperinsulinemia than of insulin resistance among individuals with obesity^38^. Insulin was reduced but not fully equalized between groups during the HINT, however, and so the residual difference between groups may have contributed to their similar glucose response at ESS. That said, the HINT did meet our pre-specified goal of bringing the ESS-I of 8 of 10 Ob participants into the baseline (BSS-I) Ln control range, and we have attempted to correct for differences in ESS-I through our analysis of insulin-normalized glycemic residuals.

We are mindful that the HINT does not prove the existence of euglycemic primary hyperinsulinemia as a common metabolic phenomenon. Rather, we intend to develop the HINT as a *screening test* that can effectively rule out primary hyperinsulinemia; a marked rise in glucose after insulin normalization makes primary hyperinsulinemia unlikely. On the other hand, an ESS glucose concentration lower than expected identifies candidates for further study. In our cohort, one Ob participant with fasting hyperinsulinemia had an ESS-G within the control-derived expected range, indicating that fasting hyperinsulinemia was required to maintain glycemia (*i.e.*, secondary), but two had ESS-G values that were lower than expected. The IST stratified these two participants by insulin sensitivity. One had an insulin resistance index within the reference range, a pattern consistent with pure primary hyperinsulinemia. The other had an elevated index, consistent with carryover hyperinsulinemia, in which hyperinsulinemia adapted to predominantly postprandial insulin resistance may persist into the fasting state. Both standardized residuals were close to the classification threshold, and so the distinction between the two subtypes requires confirmation in larger studies. Encouragingly, finding such individuals in a small cohort suggests that primary hyperinsulinemia is not uncommon among people with obesity.

Changes in FFA, whose plasma levels are exquisitely sensitive to lipolytic suppression by insulin^39,40^, are consistent with this interpretation. The HINT did not raise FFA in participants with normal fasting insulin, while FFA increased in those whose fasting hyperinsulinemia constrained lipolysis at baseline. In the one participant with evidence of pure primary hyperinsulinemia, however, halving serum insulin was associated with a change in plasma FFA comparable to that observed in Ln controls. Thus, the “excess” fasting insulin appears unnecessary for maintenance of normal fasting plasma glucose or FFA, while both would be expected to rise if hyperinsulinemia were fully compensatory.

This study has some additional limitations. The two partial HINT responders had the highest fasting insulin and showed incomplete suppression of endogenous β-cell secretion, as indicated by C-peptide concentrations^41^. The HINT may therefore be most useful for testing in people with fasting insulin levels under ∼25 μU/mL, but we suspect that primary hyperinsulinemia most often falls within this mild to moderate range in any case. Second, peripheral infusion of insulin necessarily dissipates the usual ∼2.5:1 portosystemic insulin gradient^42^. The rise in glucose even in the Ln control group thus likely reflects unavoidable under-insulinization of the liver relative to the periphery, but we do not expect it to disproportionately affect either group. Third, because this is a pilot and feasibility study, the reference group is small, and two Ln participants were excluded from the reference for the insulin resistance index because of hypoglycemia. Fourth, the glucagon infusion rate we selected, although previously validated by other groups^31,32^, did not fully replace basal glucagon at ESS. It is therefore possible that an apparently blunted rise in glucose with insulin lowering is partly related to glucagon under-replacement. We will therefore use a higher glucagon infusion rate (0.50-0.65 ng/kg/min)^34,43^ in our forthcoming full study. Nevertheless, glucagon levels did not significantly differ between groups at any time point, indicating that the Ln group was still a reliable control for the Ob group in this regard. Moreover, the clear rise in plasma glucose from baseline to ESS in 9 of 10 participants in each group indicates that lowering of insulin levels predominated over the decrease in glucagon. Finally, we did not perform tracer measurements of glucose production and disposal, but we intend to do so in the full study.

Despite these limitations, the GIST was feasible, reproducible, produced stable steady states, and allowed the glycemic response to insulin normalization and insulin resistance to be assessed within a single procedure. If confirmed in larger studies, our identification of individuals with primary hyperinsulinemia could guide the selection of candidates for clinical trials of “insulin-lowering therapy” for obesity and insulin resistance ^4,16,17^.

## Data Availability

All data produced in the present study are available upon reasonable request to the authors.

## Acknowledgements

The authors would like to thank Dr. Judith Korner (Columbia University) for serving as the study’s independent medical safety monitor; Dr. Renu Nandakumar, Ms. Elzbieta Dworakowski, and the CUIMC Biomarkers Core Laboratory team for performing the glucagon ELISA and free fatty acid assays in collaboration with the CUIMC Diabetes Research Center; Ms. Erin Poptanich, Ms. Inna Gerts-Zubkov, and the CUIMC Center for Advanced Laboratory Medicine for coordinating clinical laboratory testing; and Ms. Sonia Dobson (Columbia University) for performing phlebotomy and electrocardiograms. The authors dedicate this study to the memory of their mentor and friend, Prof. Ele Ferrannini.

## Grant support

NIH/NIDDK: P30DK063608 (to Columbia Diabetes Research Center)

NIH/NCATS: UL1TR001873 (to Irving Institute for Clinical and Translational Research)

Columbia University Department of Medicine: career startup package to J.R.C.

Louis V. Gerstner Jr. Scholars Award to J.R.C.

## Disclaimer

The content is solely the responsibility of the authors and does not necessarily represent the official views of the National Institutes of Health.

## Author contributions

L.S.: Conceptualization, data curation, formal analysis (lead), investigation, methodology, project administration, manuscript writing (lead), manuscript review & editing. I.N., E.v.R., N.B., Z.D.S.: Investigation, data curation, project administration. D.T.: Conceptualization, formal analysis, methodology, manuscript review & editing. J.R.C.: Conceptualization (lead), data curation (lead), formal analysis, funding acquisition (lead), investigation (lead), methodology (lead), project administration (lead), manuscript writing, manuscript review & editing (lead).

